# Dengue Knowledge, Attitudes, and Preventive Practices and the Knowledge-Behavior Gap Among Adults in Khartoum State, Sudan: A Cross-Sectional Study, 2026

**DOI:** 10.64898/2026.12.18.26370897

**Authors:** Salwa Eltigani, Elaf adalmonem, Maha Atta Ahmed, Hadeel Ali, Ayat Mohamed Hafiz, Mohammed Haydar, Ibrahim Adil, Einas Eltayeb, Leena Waleed, Amna yousif, Samah Awad, Nuha abd elateef, Suha Elsir

## Abstract

**Background:** Dengue fever is a growing threat in Sudan, where outbreaks continue amid conflict and weakened health and water services. Knowledge of dengue does not necessarily lead to preventive behavior. We quantified this knowledge–behavior gap among adults in Khartoum State and identified factors associated with good preventive practices.

**Methods:** We conducted a cross-sectional survey using a questionnaire on sociodemographics, dengue knowledge, attitudes, and preventive practices. Participants were recruited by convenience sampling. The gap was defined as the proportion of participants with good knowledge who did not achieve good practices. Associations were assessed using Pearson’s chi-square test and multivariable logistic regression.

**Results:** 1,059 adults, 32.1% had good knowledge and 90.7% had moderate-to-good knowledge, yet only 35.2% had good practices. The association between knowledge level and practice was weak (χ² = 54.260, p < 0.001; Cramér’s V = 0.160). Of 340 participants with good knowledge, 59.4% did not have good practices. Good practices were independently associated with higher knowledge score (aOR 1.099 per point; 95% CI 1.028–1.175), more positive attitudes (aOR 1.031 per point), reliance on public health campaigns (aOR 1.554; 1.198–2.016), age ≥35 years (aOR 1.807), female sex (aOR 1.528), and university education (aOR 1.463), but inversely with residence in Omdurman (aOR 0.684). The model explained little variation (Nagelkerke R² = 0.147).

**Conclusion:** Nearly three in five knowledgeable adults did not practice adequate dengue prevention. Control efforts should pair education with measures that make prevention feasible, such as access to preventive supplies, reliable water, and locality-targeted community action.

## Introduction

Dengue is a viral disease caused by dengue virus (DENV) and transmitted mainly by Aedes aegypti mosquitoes. About half of the world’s population is at risk, with an estimated 100–400 million infections each year. Most infections are asymptomatic or mild, but some progress to severe disease and death. No specific antiviral treatment exists, so prevention rests largely on vector control, while early detection and timely care reduce fatality in severe cases [1].

The global burden peaked in 2024, with cases reported to the World Health Organization (WHO) from more than 100 countries. Reported cases rose from 505,430 in 2000 to 14.6 million in 2024, with more than 12,000 deaths that year; from January to July 2025, over 4 million cases and more than 3,000 deaths were reported from 97 countries. In the WHO African Region, dengue remains under-recognized and under-reported because of limited surveillance and diagnostic capacity [2]. Climate change, shifting vector distribution, fragile health systems and political and financial instability all contribute to its spread, and household behaviors such as water storage and protection against bites shape community risk [3].

In Sudan, 22,418 suspected cases and 37 deaths were reported in ten of twelve states between the start of the outbreak in July 2024 and September 2025. On 23 September 2025, the Khartoum State Ministry of Health reported 14,012 cases [4].

Knowledge alone may not ensure adherence to preventive practices. Among Sudanese medical students in 2024, 58% had good knowledge and 74.1% a positive attitude, but only 46.7% had good practices. In another Sudanese study, awareness of nets, stagnant water and insecticides was 75–85%, yet only 26.7% reported good practices and knowledge was not significantly associated with practice (p = 0.147). To our knowledge, the size of this gap has not been quantified in the general adult population of Khartoum State, where conflict has disrupted water, sanitation and health services [5–6].

We therefore aimed to (i) describe dengue knowledge, attitudes and preventive practices among adults in Khartoum State; (ii) quantify the proportion of participants with good knowledge but without good preventive practices; and (iii) identify factors independently associated with good preventive practices.

## Methods

### Study design

This was a community-based cross-sectional survey of adult residents of Khartoum State, conducted from December 2025 to January 2026. Khartoum State was selected purposively because it was among the states most affected by the dengue outbreak and by problems with vector control and water supply.

### Setting

The study was reported in accordance with the Strengthening the Reporting of Observational Studies in Epidemiology (STROBE) recommendations for cross-sectional studies.

### Participants

Adults aged ≥18 years who lived in Khartoum State and gave consent were eligible. Because of the conflict, disrupted population registries and restricted movement, a non-probability convenience sample was recruited through WhatsApp (most responses), Telegram and Facebook. Participants without independent access completed the same questionnaire on a data collector’s mobile device, without interviewer involvement. The minimum sample size was 384, from the single-proportion formula n = Z²P(1−P)/d² (P = 0.50, 95% confidence, d = 0.05). Of 1,061 responses, two were excluded during cleaning, leaving 1,059 for analysis.

### Variables

The structured questionnaire was adapted from published dengue studies [5,8–9] and modified to the local context. It had four sections: sociodemographic characteristics (including district of residence, health-sector affiliation, income and history of dengue in the participant and family); knowledge (12 items; range 0–12); attitudes toward prevention and community participation (Likert items; range 0–40); and preventive practices (range 0–45). It was prepared in English, translated into Arabic and back-translated.

### Scoring and definition of the gap

Knowledge was scored one point per correct answer and classified as poor (0–5), moderate (6–9) or good (10–12). Attitudes were classified as negative (0–23), neutral (24–31) or positive (32–40). Practices were classified as poor (0–26), moderate (27–35) or good (36–45). The KBG was assessed among participants with good knowledge: those with poor or moderate practices were classified as “gap present” and those with good practices as “no gap”. The gap variable was not used as a predictor in any regression model.

### Bias

Selection bias was minimized by consecutively including eligible participants during the study period. Information bias was reduced through use of a standardized data-collection tool and trained healthcare personnel.

### Study size

The study included 1059 participants enrolled during the study period.

### Quantitative variables

Age was categorized into four groups (18-24, 25–34, and ≥35 years). Categorical variables were summarized using frequencies and percentages.

### Statistical methods

Analyses used IBM SPSS Statistics version 29. Categorical variables are presented as frequencies and percentages and continuous variables as mean ± standard deviation. Associations between categorical variables were tested with Pearson’s χ², with Cramér’s V as effect size. Multivariable binary logistic regression (outcome: good vs. not good practice; for model 4, high vs. not high knowledge) was used to estimate adjusted odds ratios (aOR) with 95% confidence intervals.

Five models examined (1) sociodemographic characteristics, (2) dengue history and information sources, (3) continuous knowledge and attitude scores, (4) predictors of high knowledge, and (5) categorical knowledge level. Fit was assessed with the model χ², Nagelkerke’s R², the Hosmer–Lemeshow test and classification accuracy, and multicollinearity with variance inflation factors.

Complete-case analysis was used (n = 1,058 for models including age, owing to one missing value). Tests were two-sided with α = 0.05; no adjustment for multiple models was made, and results are interpreted accordingly.

### Ethical considerations

The study followed the Declaration of Helsinki**. The Research Ethics Committee of the Khartoum State Ministry of Health (KRT/MOH)** reviewed the protocol and approved it (reference number: REC/KRT/MOH/2025/11/44A]. Participants gave electronic informed consent by selecting a mandatory “I agree” option before starting, could withdraw at any time, and received no incentives. No personally identifiable information was collected.

## Results

### Participants

A total of 1059 were included in the analysis. Participants were enrolled during December 2025 – January 2026.

### Descriptive data

Of the 1,059 participants, 69.7% were female and the mean age was 25.0 years; 84.7% had university-level education, 58.3% reported no monthly income, 52.1% reported previous dengue infection and 56.8% reported dengue in the family. Most participants (75%, n = 794) agreed that their individual efforts were ineffective unless neighbors or the community also took part [**Table 1**].

**Table 1:** Socio-demographic and dengue-related characteristics of participants in Khartoum State, Sudan, December 2025-January 2026 (N = 1,059)

| **Characteristic** | **N** | **%** |
|---|---|---|
| **Gender** |  |  |
| Male | 321 | 30.3 |
| Female | 738 | 69.7 |
| **Age (years)** |  |  |
| **Mean ± SD** | 25.0 ± 8.1 |  |
| 18 – 24 | 721 | 68.1 |
| 25 – 34 | 228 | 21.5 |
| ≥35 | 110 | 10.4 |
| **Education & Income** |  |  |
| University/postgraduate | 897 | 84.7 |
| No monthly income | 617 | 58.3 |
| **Residence & Occupation** |  |  |
| Khartoum | 302 | 28.5 |
| Omdurman | 592 | 55.9 |
| Bahri | 165 | 15.6 |
| Health-sector affiliation | 664 | 62.7 |
| **Dengue history** |  |  |
| Previous dengue infection (self-reported) | 552 | 52.1 |
| Dengue infection in a family member | 602 | 56.8 |
| **Community efficacy** |  |  |
| “My efforts are ineffective unless neighbors participate” | 794 | 75 |

Values are presented as n (%). Percentages are based on the total study population (n=1059).
Females predominated (69.7%), most patients were aged 18 – 24 years (68.1%), lived in Omdurman (55.9%), and had infection in family  as dengue history (56.8%).

The mean knowledge score was 8.34 ± 2.12 out of 12. Overall, 32.1% of participants (n = 340) had good knowledge and 90.7% had moderate-to-good knowledge, implying that 9.3% had poor knowledge. In contrast, only 35.2% had good preventive practices [**Table 2**].

**Table 2:** Levels of dengue-related knowledge, attitude and preventive practices among participants in Khartoum State, Sudan, December 2025-January 2026 (N = 1,059)

| **Domain / level** | **N** | **%** |
|---|---|---|
| **Knowledge (mean score ± SD: 8.35 ± 2.13; possible range: 0 - 12)** |  |  |
| Good (10-12) | 340 | 32.1 |
| Moderate (6 – 9) | 616 | 58.2 |
| Poor (0 – 5) | 103 | 9.7 |
| **Attitude (mean score ± SD: 24.0 ± 5.7; possible range: 8 - 40)** |  |  |
| Good (32 – 40) | 71 | 6.7 |
| Moderate (24 – 31) | 549 | 51.8 |
| Poor (8 – 23) | 439 | 41.5 |
| **Preventive practice (mean score ± SD: 31.6 ± 8.2; possible range: 0 - 44)** |  |  |
| Good (36 – 44) | 373 | 35.2 |
| Moderate (27 – 35) | 399 | 37.7 |
| Poor (0 – 26) | 287 | 27.1 |

Data are presented as n (%). Percentages are calculated using N= 1059. SD, standard  deviation. Score categories are reproduced from the supplied tale; confirm that the cut-off points were defined a priori in the Methods section.

Knowledge level was associated with practice level, but the association was weak (χ² = 54.260, p < 0.001; Cramér’s V = 0.160). Among the 340 participants with good knowledge, 202 (59.4%) did not have good practices (gap present) and 138 (40.6%) did as shown in [**Table 3**].

**Table 3:** Preventive practice level by knowledge level and magnitude of the knowledge–behavior gap among participants in Khartoum State, Sudan, December 2025- January 2026 (n=1059) in Khartoum State, Sudan, December 2025 – January 2026 (n=1059)

| **Knowledge level** | **Total n** | **Good practice, n (%)** | **Moderate/Poor, n (%)** |
|---|---|---|---|
| Good Knowledge | 340 | 130 (38.2) | 210 (61.8) |
| Moderate Knowledge | 616 | 221 (35.9) | 395 (64.1) |
| Poor Knowledge | 103 | 22 (21.4) | 81 (78.6) |
| All Participants | 1059 | 373 (35.2) | 686 (64.8) |

Good preventive practice was defined as a practice score of 36-44 out of 44; moderate/poor practice was defined as a score below 36. Percentages are calculated within each knowledge-level row. The knowledge-behavior gap among participants with good knowledge was 210/340 (61.8%).

### Outcome data

In multivariable analysis each additional knowledge point (aOR 1.099) and attitude point (aOR 1.031) was associated with higher odds of good practice; in terms of the score ranges, these correspond to an aOR of about 1.46 for a 4-point difference in knowledge and about 1.28 for an 8-point difference in attitude, assuming linearity. Reliance on public health campaigns (aOR 1.554), age ≥35 years versus 18–24 (aOR 1.807), female sex (aOR 1.528) and university/postgraduate education (aOR 1.463) were also associated with good practice, whereas residence in Omdurman was associated with lower odds (aOR 0.684). Neither personal nor family history of dengue was independently associated with practice. The integrated model explained a small share of the variation in practice (Nagelkerke R² = 0.147). Health-sector affiliation was the strongest correlate of high knowledge (aOR 2.104, p < 0.001) but not of practice [**Table 4**].

**Table 4:** Independent predictors of good preventive practice (multivariable logistic regression) among participants in Khartoum State, Sudan, December 2025 – January 2026 (n=1059)

| **Predicator (reference)** | **Model** | **aOR** | **95% CI** | **P-value** |
|---|---|---|---|---|
| **Cognitive factor** |  |  |  |  |
| Knowledge score (per point) | 3 | 1.111 | 1.042 - 1.185 | 0.001 |
| Attitude score (per point) | 3 | 0.991 | 0.968 - 1.015 | 0.465 |
| **Socio-demographic factors** |  |  |  |  |
| Age ≥ 35 years (18-24) | 1 | 1.807 | 1.175-2.778 | 0.007 |
| Female(male) | 1 | 1.439 | 1.065 – 1.943 | 0.018 |
| University/postgraduate (lower) | 1 | 1.383 | 0.931 - 2.053 | 0.108 |
| Residence: Omdurman (reference locality) | 1 | 0.640 | 0.438-0.935 | 0.021 |

Adjusted OR, adjusted odds ratio; CI, confidence interval. Outcome: good preventive practice (score 36–44) versus moderate/poor practice. The source reports a Nagelkerke R<sup>2</sup> of 0.147 for the integrated model. The source also states that models including age had n=1058.

### Main results

A substantial knowledge-practice gap was identified among participants, with higher knowledge scores and female gender associated with better preventive practices, while residence in Omdurman was associated with lower odds of good practice; health-sector affiliation was associated with higher knowledge but not preventive practice.

### Other analyses

Adjusted multivariable models were reported. The manuscript currently states that chi-square tests and Pearson correlation were used; numerical test results and p-values should be added wherever these analyses were performed.

### Discussion

In this survey of 1,059 adults in Khartoum State, knowledge was fairly good (90.7% moderate-to-good; mean 8.34/12) but good preventive practice was reached by only 35.2%. Among the 340 participants with good knowledge, 59.4% did not have good practices. This is consistent with Sudanese studies reporting that awareness exceeded practice [5,6], and shows that the pattern also holds among adults in the general community during a humanitarian crisis .

The KAP model assumes that more knowledge leads to better practice [11]. Our data fit this only weakly: the association was small (Cramér’s V = 0.160), the per-point odds ratios for knowledge (1.099) and attitudes (1.031) were modest, and the integrated model left most variation unexplained (Nagelkerke R² = 0.147; a pseudo-R² and not a literal proportion of variance explained). Health-sector affiliation doubled the odds of high knowledge yet did not translate into better household practice, suggesting that capacity to act matters as much as awareness.

Several explanations are plausible, although only some were measured in this study. First, collapsed water services may force households to store open water regardless of awareness. Second, 58.3% of participants reported no income, which may limit access to nets, screens and repellents. Third, 75% (n = 794) felt that individual efforts were ineffective unless neighbors also acted, which points to limited collective efficacy. Fourth, prolonged exposure to violence and insecurity may reduce the perceived priority of dengue; this last explanation is speculative because risk perception was not measured. Income and perceived collective efficacy were measured but not tested as predictors of practice in the models reported here, so these mechanisms remain hypotheses.

Strengths include a sample nearly three times the minimum requirement, coverage of multiple localities, a standardized questionnaire used for all participants, a clearly defined gap measure, and data from a setting where evidence is scarce.

Limitations are as follows. The cross-sectional design precludes causal inference. Convenience sampling through social media, necessitated by the conflict, limits generalizability: the sample was young, mostly female and highly educated, and people without phones or internet access were probably under-represented. Data were self-reported and may be affected by recall and social-desirability bias, and previous infection was not laboratory-confirmed. The knowledge-level cut-offs and the 36–45 thresholds for good practice, though predefined, are conventional and may influence the size of the gap. Finally, several models were fitted without correction for multiple testing, so borderline associations (for example education, p = 0.048) should be interpreted with caution.

### Conclusion

About three in five adults with good dengue knowledge in Khartoum State did not practice adequate household prevention, and individual-level factors explained little of the variation in practice. Dengue control in this setting should combine education with measures that make prevention feasible, namely access to preventive supplies, reliable water and locality-targeted community action. Longitudinal and mixed-methods studies should examine the structural, economic and social factors behind the unexplained variation and whether closing the gap reduces transmission.

### What is already known?

Dengue prevention depends on community knowledge, attitudes, and adoption of appropriate preventive practices. However, adequate knowledge does not always translate into effective behavior.

### What does this study add?

This study identifies a substantial knowledge-practice gap among residents of Khartoum State, demonstrating that higher knowledge and female gender were associated with better preventive practices, while health-sector affiliation was associated with higher knowledge but not better preventive behavior.

### What is unknown?

The factors underlying the gap between dengue knowledge and preventive behavior remain insufficiently understood, particularly the influence of socioeconomic barriers, access to preventive resources, and community-level interventions in conflict-affected settings.

## Declarations

### Data Availability Statement

The datasets generated and/or analyzed during the current study are not publicly available due to patient confidentiality and hospital data protection policies in Sudan. De-identified data may be made available upon reasonable request, subject to approval by the Khartoum State Ministry of Health, Directorate of Training and Research. Requests for data access should be directed to the Directorate of Training and Research.

### Ethical Approval and Informed Consent

The study followed the Declaration of Helsinki**. The Research Ethics Committee of the Khartoum State Ministry of Health (KRT/MOH)** reviewed the protocol and approved it (reference number: REC/KRT/MOH/2025/11/44A]. Participants gave electronic informed consent by selecting a mandatory “I agree” option before starting, could withdraw at any time, and received no incentives. No personally identifiable information was collected.

Written informed consent was obtained from all participants before enrolment in the study. Consent was documented using signed consent forms or thumbprints.

The study was conducted in accordance with relevant institutional ethical guidelines and Declaration of Helsinki.

### Consent for publication

Not applicable. No identifiable individual-level information is included in this manuscript.

### Author contributions

Salwa Eltigani : Conceptualization, methodology, supervision, investigation, data curation, formal analysis, interpretation of results, writing—review and editing.

Elaf abdalmonem : Contributed to design, investigation, data and drafting of manuscript. Maha Atta Ahmed: Contributed to design, investigation, data and drafting of manuscript. Hadeel Ali: Contributed to design, investigation, data and drafting of manuscript. Mohammed Haydar: Contribute to supervision and guidance in design and manuscript drafting. Ayat Mohammed Hafiz: Data analysis and drafting of the manuscript. Ibrahim Adil, Einas Eltayeb, Leena Waleed, Amna yousif, Samah Awad, Nuha abd elateef, SUHA ELSIR: Collected data. All authors reviewed and approved the final manuscript.

